# Functional outcomes in *STXBP1*-related disorder correlate with EEG spectral features

**DOI:** 10.64898/2026.12.02.26369426

**Authors:** Ian McSalley, Sarah M Ruggiero, Torrey Chisari, Peter D Galer, Bintou Bane, Kristin Cunningham, Rency Dhaduk, Shiva Ganesan, Alexander K. Gonzalez, Carlyn Glatts, Alicia Harrison, Michael C Kaufman, Macie McCarthy, Johanna Mercurio, Maya Mosner, JoeyLynn Nolan, Julie Orlando, Viveknarayanan Padmanabhan, Samuel Pierce, Sarah Tefft, Charlene Woo, Stephanie Zbikowski, Andrea Miele, Scott Demarest, Zachary Grinspan, Hsiao-Tuan Chao, Juliet Knowles, Elizabeth Berry-Kravis, Sepideh Tabarestani, James Goss, Charlene Son Rigby, Benjamin Prosser, Michael Boland, Ingo Helbig, Eric Marsh, Jillian L McKee

**Affiliations:** Department of Biomedical and Health Informatics (DBHi), Children’s Hospital of Philadelphia, Philadelphia, PA, 19146, USA; The Center for Epilepsy and Neurodevelopmental Disorders (ENDD), Philadelphia, PA, 19104, USA; Division of Neurology, Children’s Hospital of Philadelphia, Philadelphia, PA, 19104, USA; The Epilepsy NeuroGenetics Initiative (ENGIN), Children’s Hospital of Philadelphia, Philadelphia, PA, 19104, USA, Department of Neurology, University of Pennsylvania Perelman School of Medicine, Philadelphia, PA, 19104, USA; Division of Developmental and Behavioral Pediatrics, Children’s Hospital of Philadelphia, Philadelphia, Pennsylvania, USA; Department of Pediatrics/Neurology, University of Colorado and Children’s Hospital Colorado, Aurora, Colorado, USA; Weill Cornell Medicine, New York, New York, USA; Texas Children’s Hospital, Houston, Texas, USA; Cain Pediatric Neurology Research Foundation Laboratories, Jan and Dan Duncan Neurological Research Institute, Texas Children’s Hospital, Houston, Texas, USA; Department of Pediatrics, Section of Neurology and Developmental Neuroscience, Baylor College of Medicine, Houston, Texas, USA; Department of Molecular and Human Genetics, Baylor College of Medicine, Houston, Texas, USA; Department of Neuroscience, Baylor College of Medicine, Houston, Texas, USA; McNair Medical Institute, Robert and Janice McNair Foundation, Houston, Texas, USA; Department of Neurology, Stanford University, Stanford, California, USA; Department of Pediatrics, Neurological Sciences, Anatomy, and Cell Biology, Rush University Medical Center, Chicago, Illinois, USA; STXBP1 Foundation, Holly Springs, North Carolina, USA; Department of Physiology, University of Pennsylvania, Philadelphia, Pennsylvania, USA; Department of Neurology, University of Pennsylvania Perelman School of Medicine, Philadelphia, Pennsylvania, USA

**Keywords:** *STXBP1*, developmental epileptic encephalopathy, EEG, spectral features, biomarker, natural history study

## Abstract

*STXBP1-*related disorder (*STXBP1*-RD) is one of the most common genetic causes of developmental and epileptic encephalopathy, with existing literature describing a spectrum of phenotypic heterogeneity across developmental trajectories, seizure burden, and movement disorders. This variability poses a major barrier to trial design as disease-modifying therapies approach clinical trials. In addition, typical endpoints like clinical scale evaluations and seizure frequency monitoring carry inherent limitations in *STXBP1*-RD; behavioral features can confound test performance, while subtle seizure types complicate accurate quantification. As such, we investigate the utility of quantitative electroencephalogram (qEEG) measures as potential biomarker endpoints.

We assembled a comprehensive cohort of individuals with *STXBP1*-RD by identifying retrospective clinical EEGs (n=33 individuals, 182 EEGs) and prospectively collecting high-density resting-state recordings from participants (n=115 individuals, 295 EEGs) in an ongoing natural history study (STARR). From these EEG recordings, we extracted spectral features in the form of canonical powerbands (e.g. delta:1-4Hz) and powerband ratios (e.g. alpha:delta). We trained random forest (RF) models to classify *STXBP1*-RD EEGs from age-matched control EEGs as well as EEGs from a broad pediatric epilepsy cohort. Feature importance was evaluated to understand which spectral features distinguished *STXBP1*-RD from neurotypical and epilepsy controls. To explore the relationship between these features and developmental assessments, we assessed pairwise correlations between individual spectral features and developmental outcome measures. Finally, we used intraclass correlation coefficients to measure the longitudinal stability of all EEG spectral features.

RF models identified alpha:theta powerband ratios as the most distinct features. Model performance showed good discrimination against control (AUC=0.83) and fair discrimination against a broad epilepsy cohort (AUC=0.67), with continuous trajectory modeling demonstrating that *STXBP1*-RD cohorts exhibit a flattened developmental trend in alpha:theta compared to both cohorts (control: p=<0.001; broad epilepsy: p<0.005). Furthermore, global alpha:theta ratios display positive correlations with standardized developmental assessments across gross motor (Bayley-4-GM: p=0.011, GMFM-66: p=0.028, S-CSA-GM: p=0.029), fine motor (Bayley-4-FM: p=0.022, PDMS-3-Eye-Hand: p=0.032), and cognition (Bayley-4-Cog: p=0.032) domains. Additionally, we found alpha:theta measures had the highest longitudinal stability (ICC=0.66-0.81) of all spectral EEG features.

Our results suggest that alpha:theta powerband ratios distinguish *STXBP1*-RD from more general cohorts, correlate with developmental outcomes across multiple domains, and are reliable longitudinal electrophysiological measures. Together, these findings establish alpha:theta ratios as dependable, scalable biomarkers of disease severity. Their integration into upcoming trial protocols will provide a crucial, objective benchmark for assessing therapeutic efficacy in *STXBP1*-RD.

## Introduction

*STXBP1*-related disorder (*STXBP1*-RD), one of the most common monogenic causes of epilepsy and neurodevelopmental impairment, has seen an explosive growth of knowledge since its discovery in 2008.^1^ Over 500 individuals with the disorder have been described,^2, 3^ and this gene is now thought to be one of the more common causes of epileptic encephalopathy in children.^4^ Concurrently, the potential for precision medicine approaches for *STXBP1* and other neurogenetic conditions has grown vastly in a matter of years.^5, 6^ As *STXBP1*-RD is a heterogeneous disorder across affected individuals, discriminating the effects of treatments from disease natural history has been notoriously difficult. Individuals with *STXBP1*-RD have various complex features, including developmental delay that ranges from moderate to profound, epilepsy in approximately 80-90% of individuals, and a complex movement disorder in a yet undefined percentage of people.^3, 7, 8^ Epilepsy in *STXBP1*-RD has been demonstrated to vary significantly across the lifespan, with age of onset varying from day of life one to teenage years,^9, 10^ varying seizure types, and seizure patterns that are highly individual.

Because this condition can be so variable across individuals, establishing the true longitudinal natural history for *STXBP1*-RD is essential, as multiple disease modifying treatments are close to investigational readiness.^11, 12^ A prospective natural history study of *STXBP1*-RD is ongoing, within which longitudinal developmental outcome and seizure data are collected, including developmental assessments such as the Gross Motor Function Measure 66 (GMFM-66), Bayley Scales of Infant and Toddler Development IV (Bayley-4), Peabody Developmental Motor Scales III (PDMS-3), Childhood Autism Rating Scale II (CARS-2) and the *STXBP1* Clinical Severity Assessment (S-CSA).^13^ Cross-sectional analysis has shown that these clinical outcomes are well-tolerated by research participants, with uncommon floor or ceiling effects, and that there are strong associations between all measures of the Bayley-4, PDMS-3, and GMFM-66, suggesting suitability of these measures for clinical practice and future clinical trials.^14^

While established clinical outcome measures show promise within the *STXBP1*-RD population, establishing quantitative biomarkers remains a priority. It remains unclear how responsive developmental outcomes might be in response to a disease-modifying therapy, and individuals with *STXBP1*-RD and other neurogenetic conditions have prominent autistic and behavioral features that can lead to variable performance on developmental assessments.^15, 16^ In addition, while epilepsy creates significant disease burden in *STXBP1*, targeting seizures as a primary trial outcome has limitations. Seizure burden in *STXBP1*-RD is often most severe in early infancy, often before children are diagnosed, and many of the most common seizure types in this disorder are uncountable from a clinical trial perspective, including infantile spasms, some focal seizures with impaired consciousness, and nocturnal seizures.^3, 10, 17^ However, disease modifying therapy trials in other neurogenetic conditions have recently reported failures when relying on clinical outcome measures as primary trial endpoints.^18^ Finally, the FDA is supportive of the use of biomarkers in disease modifying trials to provide evidence of drug efficacy.^19^

Individuals with *STXBP1-*RD are known to have observable differences in spectral features on clinical electroencephalogram (EEG) analysis, which are present whether or not children have epilepsy or a history of seizures.^17, 20^ Clinical EEG is commonly used to identify seizures, or to assess the risk for future seizures, and is interpreted visually by neurologists to guide clinical care. Quantitative EEG (qEEG) analysis expands beyond the capacity of trained human readers, allowing for computational quantification of EEG features. Unique qEEG signatures have been observed previously in many neurodevelopmental disorders, including ADHD and autism.^21^ In addition, qEEG is an emerging method that has been used as a measure of disease severity within other genetic epilepsy populations.^22, 23^ In a recent publication from our group, a qEEG signature of *STXBP1*-RD was established, highlighting that individuals with *STXBP1*-RD demonstrate abnormal spectral features, including reduced alpha:theta ratios compared to control populations. This was shown to be most prominent in frontal electrodes in *STXBP1*-RD in contrast to epilepsies with a similar burden of disease, such as *SYNGAP1* and *SCN1A*, which demonstrated occipital and parietal abnormalities, respectively.^24^ Another study of EEG biomarkers in *STXBP1*-RD also demonstrated predominant frontal slow activity in a pattern correlating with phenotypic severity. ^25^ Additionally, qEEG signatures have been shown to correlate with developmental outcomes in other genetic epilepsy syndromes, including Angelman Syndrome,^25^ Rett Syndrome,^22, 23^ and *CDKL5*-related disorder.^26^

To address the urgent need for objective biomarkers for upcoming clinical trials, data from a prospective natural history study of *STXBP1*-RD, including high-density EEGs and paired clinical outcome assessments such as the Bayley-4, PDMS-3, GMFM-66, CARS-2, and S-CSA, were leveraged to determine whether qEEG spectral features tracked developmental outcome measures. Through this analysis, we establish one of the first biomarkers for *STXBP1*-RD severity. This study represents a critical first step towards developing consistent and reliable biomarkers for *STXBP1*-RD.

## Materials and methods

### Participant recruitment

Four unique cohorts were included in this study, including participants in the *STXBP1* Clinical Trial Ready (STARR) natural history study (ClinicalTrials.gov: NCT06555965), individuals with *STXBP1*-RD who had clinically obtained EEGs at Children’s Hospital of Philadelphia (CHOP), individuals with epilepsy and no genetic diagnosis (herein referred to as the ‘broad epilepsy’ cohort) who had clinically obtained EEGs, and neurotypical controls who had clinical EEGs. For all individuals in the natural history study, informed consent was obtained from parents of all probands in agreement with the Declaration of Helsinki. Participants of all ages were ascertained in partnership with the *STXBP1* Foundation. All genetic diagnoses were reviewed by a certified genetic counselor before enrollment into the study. The complete STARR study protocol, procedures and cross-sectional results of outcome measures have been described previously.^13, 14^ In brief, individuals were assessed at a cadence of every 6 months, whenever possible. The developmental tests for all participants included: the Bayley-4,^27^ Childhood Autism Rating Scale 2 (CARS-2, completed at initial visit for participants >30 months),^28^ *STXBP1* Clinical Severity Assessment (S-CSA),^29^ Gross Motor Function-66 (GMFM-66)^30^ for individuals over five months old, and the Hand Manipulation and Eye-Hand Coordination domains of the Peabody Developmental Motor Scales Third Edition (PDMS-3),^31^ among other assessments.

Individuals with *STXBP1*-RD and a clinical EEG were identified through CHOP’s Epilepsy Neurogenetics program clinical database, free-text screening of electronic health records (EHRs), and cross-referencing existing STARR participants. Children less than two months of age were excluded. The broad epilepsy cohort was constructed by first screening all recipients of clinical EEGs at CHOP for an epilepsy diagnosis code (ICD10: G40), then removing participants with existing relevant genetic findings through review of genetic testing reports, and filtering to support 3:1 age-matching with the *STXBP1*-RD clinical EEGs, limiting to a single recording per individual. Additionally, we utilized a previously reported cohort of 816 typically developing control individuals.^32^ This cohort consists of individuals with only normal EEG reports and EHRs without epilepsy or neurodevelopmental ICD9/10 codes, over a look-back window of at least 2 years.

### *STXBP1*-RD Symptom Profiles

When selecting outcome measures for future trials, it is critical to consider the frequency of specific phenotypes and their impact on caregivers. Data from studies of symptoms and caregiver impact in *STXBP1*-RD were harmonized from various sources, including the STARR prospective natural history study, a retrospective study of 534 individuals with *STXBP1*-RD,^3^ a previously published disease concept model of *STXBP1*-RD,^16^ and a Voice of the Patient report published by the *STXBP1* Foundation,^33^ in which parents were surveyed regarding the impact of *STXBP1*-RD on their child. The presence and absence of each symptom within the STARR study dataset was determined through chart and research database review. From the retrospective dataset, presence or absence of a symptom was determined through methods previously described.^3^ For data from the previously published disease concept model, in which parents were interviewed about their experience caregiving for a child with *STXBP1*-RD through a thorough structured interview, a symptom was determined to be present in a person if it was mentioned once or more during the course of the structured interview. The Voice of the Patient report was distributed through the *STXBP1* disorders foundation to all patients within their contact database, and was advertised to parents through email, social media, and patient conferences and gatherings. Participants in this survey (n=102) were asked numerous questions, including the question for which data was analyzed for this study: “Which of the following *STXBP1*-related health concerns has your loved one ever had? Select ALL that apply.”

### EEG collection

All clinically-obtained EEGs were recorded through the course of routine patient care within the CHOP care network. All recordings were collected using standard 10-20 electrode placement. EEGs were collected in both in- and outpatient settings, ranging from ∼20 minutes to multiple days in duration. In the event of longer recordings, only the first four hours were used for analysis.

Through the STARR study, EEG recordings were performed using a high-density 128-channel MagstimEGI electrode net recording system. Research participants with confirmed diagnoses of *STXBP1*-RD had the electrode cap applied by a trained professional. A 15-minute resting state recording was performed for every participant during their natural history study visit. During this resting state recording, the environment was controlled whenever possible; lights were dimmed, and noise in the room was kept to a minimum. Individuals were permitted to watch entertainment on a muted and dimmed tablet or phone, in cases where they were not able to tolerate the procedure otherwise.

### EEG preprocessing and spectral feature extraction

All EEG recordings were processed using a previously published pipeline for power spectral density analysis.^32^ In brief, this workflow downsamples all recordings to 200Hz, applies a 0.5-70Hz bandpass filter, uses MNE-ICALabel for artifact removal,^34^ applies a Laplacian montage (Euclidean distance was used to define local groupings in high-density recordings), and segments the recording into 4-second epochs. Epochs are then screened for line length and amplitude tolerances, as well as for annotations indicating that resting state was not achieved (movement, etc.). After preprocessing is complete, only recordings with fifteen or more epochs passing screening are retained for further analysis.

Bandpower is estimated through Welch’s method for each electrode across all epochs and for each of the following canonical powerbands: delta (1-4Hz), theta (4-8Hz), alpha (8-13Hz), and beta (13-30Hz). Relative power and powerband ratios (e.g. alpha:delta) are then calculated. The median measured spectral features are determined for each electrode across every epoch. For global features, the median is taken across all electrodes; for regional features, only among electrodes within anatomical spatial subgroupings (e.g. central) are used.

### Random forest modeling

To assess feature weights in distinguishing *STXBP1*-RD EEG recordings from comparison cohorts, we implemented random forest classification models utilizing a Leave-One-Subject-Out (LOSO) cross-validation framework. Comparator cohorts were constructed with 1:1 age-matching for all case recordings. Global and regional spectral feature sets were evaluated in independent models; age was included as a feature in all models. Model discrimination was measured using the receiver operating characteristic area under the curve (ROC-AUC), with feature importance assessed through mean decrease of Gini across all folds.^32^

### Statistical analysis

Cross-cohort comparisons were assessed two-fold: in age-binned analyses, clinical *STXBP1*-RD patients were restricted to their earliest EEG recording (if multiple) in each age-bin, 3:1 age-matching was used for each comparison cohort, and Mann-Whitney U tests were conducted to assess significance; in continuous age analyses, a linear model was fit with a spectral feature as the response variable, incorporating interacting covariates for age and cohort. Estimated marginal trends were calculated to compare slopes as a function of age across cohorts. Correlation between developmental assessments and spectral features were assessed through iterative fitting of linear models, modeling assessment scores with covariates for age and qEEG measure. Spectral feature covariate regression coefficients and corresponding p-values were reported. In all linear models, age was log2-transformed to account for non-linear developmental scaling; multiple testing corrections were applied in all applicable comparisons using a Benjamini-Hochberg correction. All statistical analyses were performed using the R Statistical Framework.

### Data availability

The data that support the findings of this study are available on request from the corresponding author. The data are not publicly available due to privacy or ethical restrictions.

## Results

### Disease severity in *STXBP1* is defined by multifactorial domains and is heterogeneous

Through the harmonization of symptoms of *STXBP1*-RD across multiple sources, we find that the prevalence and perceived impact of various symptoms is largely dependent on the data source, further complicating the selection of appropriate outcome measures. First, when comparing retrospectively (EHR and literature) and prospectively (STARR) collected cohorts of *STXBP1*-RD, we found that symptoms were reported at distinctly different rates (*Figure 1A*). Features that often would escape mention in case reports, such as atypical behavior, involuntary movements, stereotypies, and sleep abnormalities were all found more commonly in the prospective cohort. Conversely, some features associated with more severe epilepsy, such as epileptic spasms, were reported more often in the literature than in the prospective cohort. Second, when comparing symptoms elicited through parent interview (Disease Concept Model) to those elicited from caregiver surveys, symptoms are reported at similar frequencies, though there are notable divergences in reports of muscular symptoms (such as impacts to muscle tone), tremor, and respiratory impacts (*Figure 1B*). This variability likely reflects the differences in approach to data acquisition; Disease Concept Model interviews intentionally focused on the symptoms that affected day to day life the most for participants, whereas Caregiver Surveys asked participants to select all symptoms that pertained to their child.

**Figure 1.**
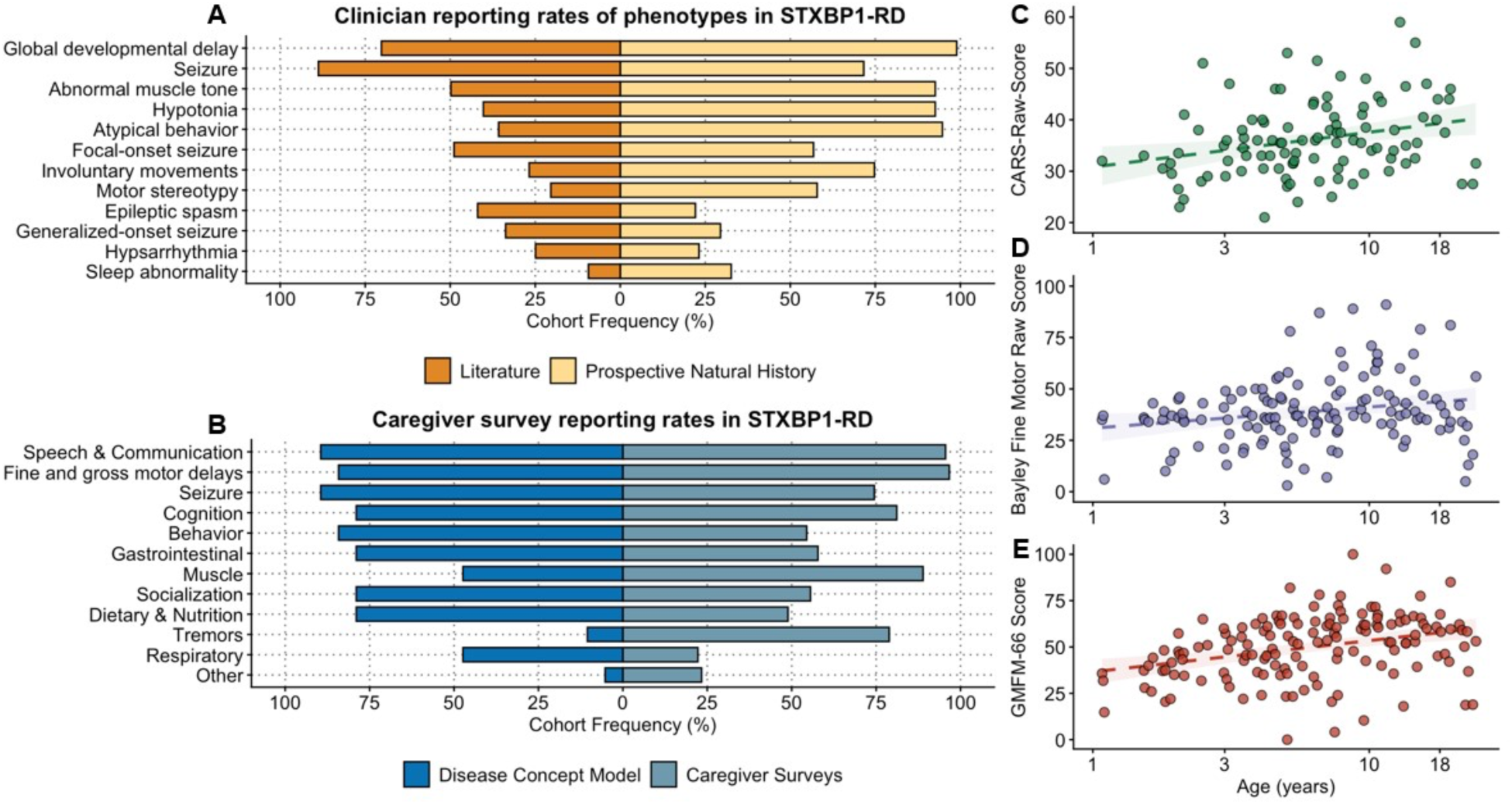
Phenotype reporting and developmental outcome measures. Cohort occurrence rates of phenotype terms as reported through clinical interviews (A) and caregiver surveys (B). Baseline developmental assessment scores collected through the STARR study – CARS2 (C), Bayley-4 fine motor (D), and GMFM-66 (E).

Impact of *STXBP1*-RD can also be measured through standardized developmental assessments, such as the Childhood Autism Rating Scale 2 (CARS-2) (*Figure 1C*), Bayley Fine Motor Subtest (*Figure 1D*), and GMFM-66 (*Figure 1E*). All data presented is from participants in the STARR study who also had concurrent research EEGs. Out of n=91 participants evaluated with the CARS-2, 7.7% had no symptoms of autism, 29.7% had mild or moderate symptoms, and 62.6% had severe symptoms. Data from the Fine Motor subtest of the Bayley-4 demonstrates that participants show a range of skills but are uniformly globally delayed, and despite using the Bayley-4 significantly out of the intended age range, participants show little floor or ceiling effects. Finally, results of the GMFM-66 additionally demonstrate global delay of all participants in gross motor skills, with more acquisition of skills demonstrated over time when compared to fine motor skill attainment. Full floor-ceiling effects and assessment range and feasibility has been fully described previously.^14, 35^

These analyses demonstrate that *STXBP1*-RD is a remarkably heterogeneous disorder, and that the approach to describing and defining the disorder significantly impacts the range of symptoms and symptom impacts that are seen and reported. Given the marked heterogeneity found in the disorder, objective measures of symptom impact might serve as a complimentary approach to assessing disease severity and response to treatment.

### EEG data can be collected from both clinical and research settings

Quantitative EEG (qEEG) studies are often constrained by limited data availability due to resource requirements for prospective data collection and difficulties with searchability and accessibility of retrospective datasets archived within healthcare institutions. These constraints compound with small cohorts, complicating the investigation of targeted homogenous cohorts in NDDs, such as those defined by monogenic etiologies. To overcome these limitations, we first standardized a workflow for the retrieval of retrospective data: identifying relevant genetic testing results, linking them through the EHR to archived EEG metadata, and extracting recordings for processing. Targeting individuals with *STXBP1*-RD, we were able to recover 182 recordings from 33 individuals; with all recordings passing quality control filters. Prospectively, through the STARR natural history study, we were able to collect 15-minute resting state recordings using a high density 128-channel cap. To date, 300 EEGs have been collected from 115/124 participants – with 93% of participants completing the protocol and 98% of collected EEGs (N=295) passing quality control. Participants unable to tolerate the research EEG were limited by behavioral problems in all cases.

Through this dual-method collection paradigm, we create two *STXBP1*-RD datasets: one clinically collected with comparison cohorts (i.e. typically developing controls and a broad epilepsy cohort) and a research cohort with paired developmental assessments.

**Figure 2.**
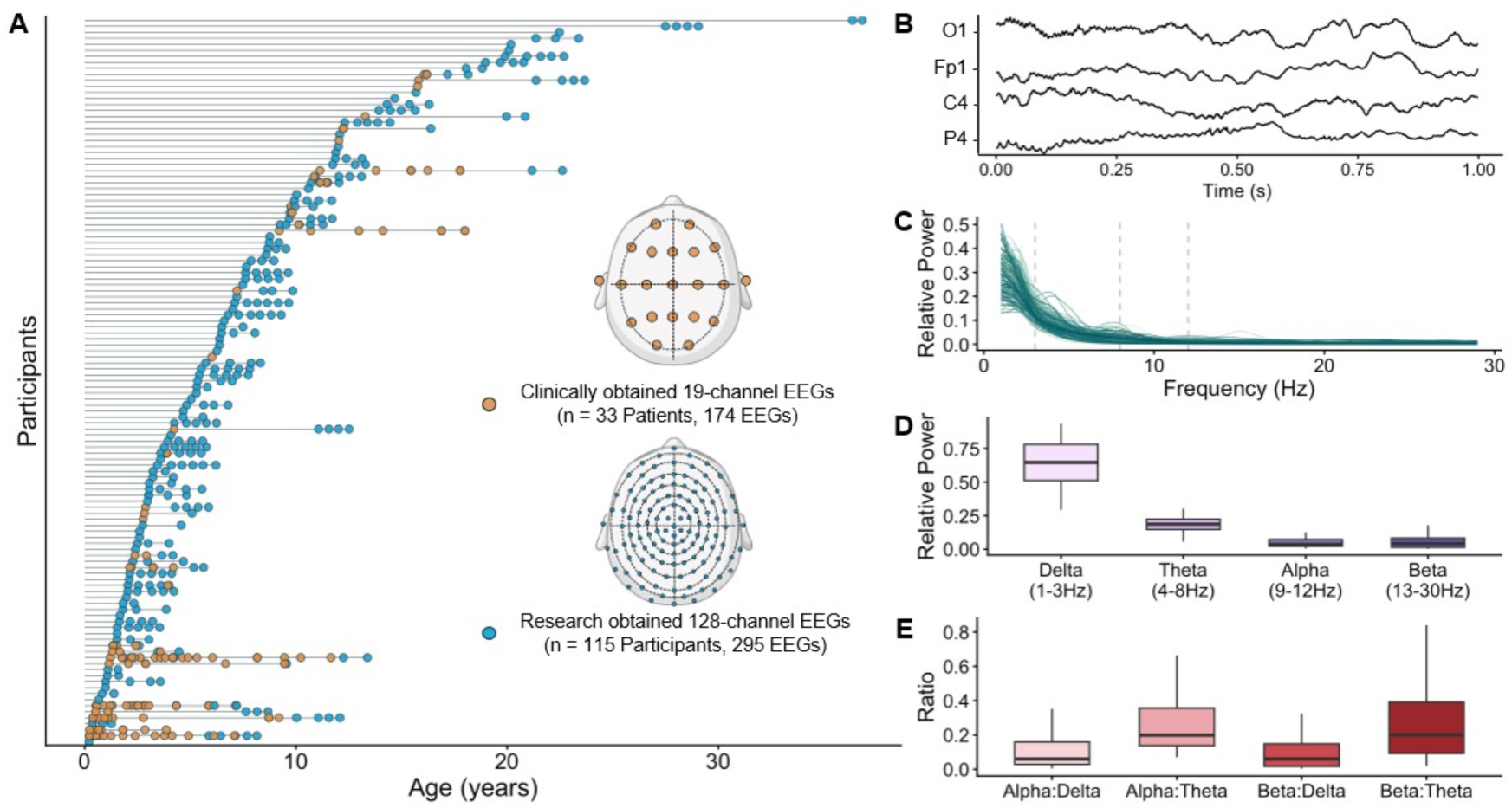
EEG data inventory and preprocessing overview. (A) *STXBP1*-RD EEG recordings by patient/study participant collected over age span; this includes both clinically obtained 10-20 recordings (gold) and high-density recordings (blue) collected through the STARR study. (B) EEG tracings shown from four channels (O1, Fp1, C4, P4) after the application of filters and artifact removal. (C) Median Fourier transformation outputs across all epochs and channels, shown for all clinically collected *STXBP1*-RD EEGs. Assessed spectral features include global and regional (e.g. frontal) powerbands (D) and composite powerband ratios (E).

### Alpha:theta ratios distinguish *STXBP1*-RD from comparator cohorts

To facilitate unbiased spectral feature prioritization, we trained and tested random forest models using a LOSO-CV framework (*Figure 3*) and 1:1 age-matching across cohorts. In total, four models were run, with the *STXBP1*-RD EEGs compared separately to each control cohort (neurotypical and broad epilepsy), either using globally or regionally measured features. In both cohort comparisons, regional feature sets had higher performance (vs controls: global (AUC = 0.80), regional (AUC = 0.83); vs broad epilepsy: global (AUC = 0.62), regional (AUC = 0.67), *Figure 3A,B*). Model feature importance, evaluated with Gini decrease between folds, demonstrated that alpha:theta was the most informative feature in both global comparisons, while frontal alpha:theta was the strongest driver in both regional comparisons (*Figure 3C,D*). Notably, model performance was higher when discriminating *STXBP1*-RD EEGs from neurotypical controls than from an epilepsy cohort, suggesting a relationship between phenotypic and spectral similarities. These findings indicate that measures of alpha:theta in *STXBP1*-RD, particularly when measured frontally, have the highest diagnostic biomaker potential among spectral features.

**Figure 3.**
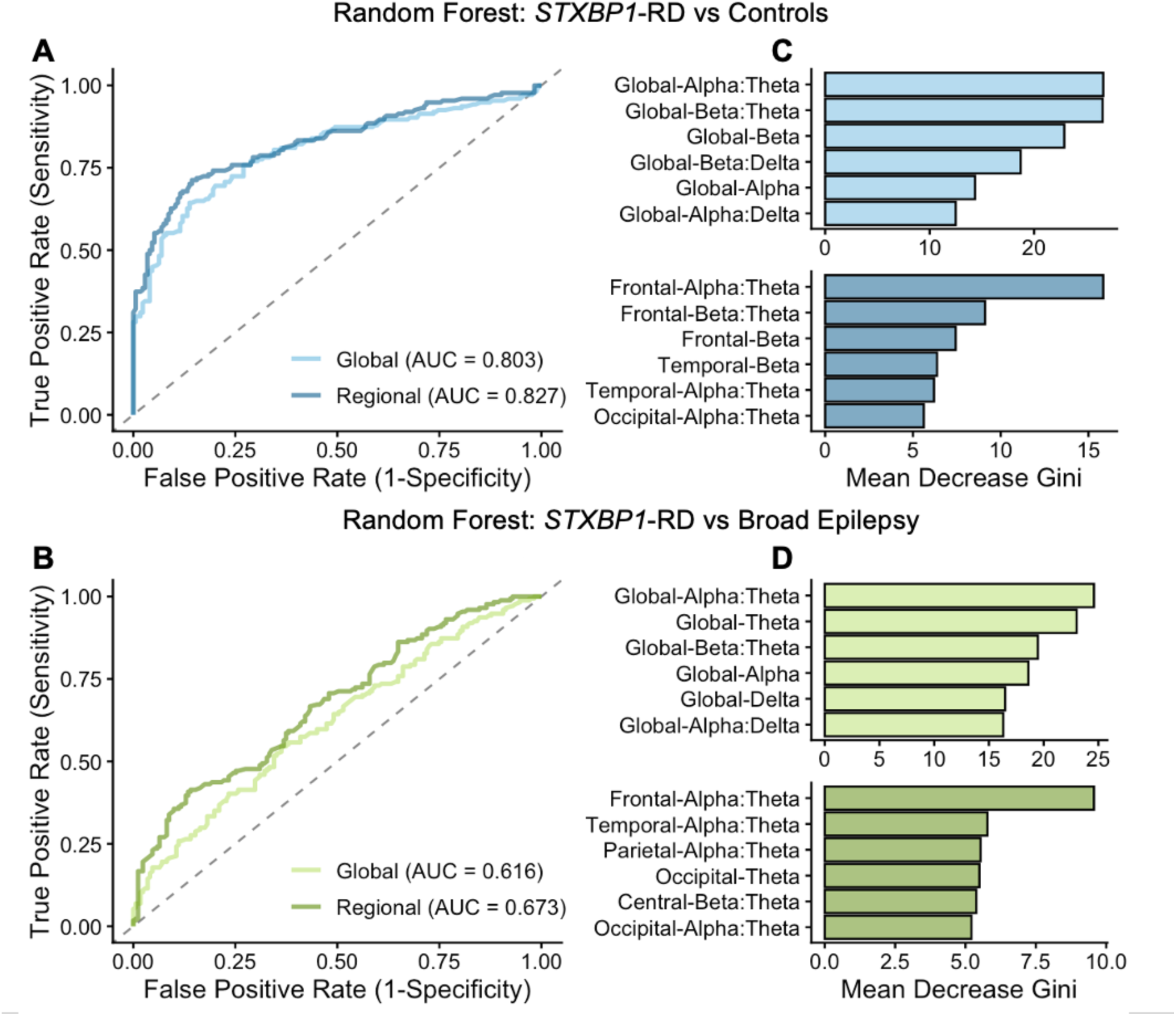
Random forest classifier feature prioritization. Random forest models were trained and tested in classification tasks, identifying *STXBP1*-RD from age-matched controls or broad epilepsy cohort patients, using age and either global or regional spectral feature sets. Receiver operating characteristic (ROC) curves are shown displaying model performance with colored lines indicating feature set (A,B). Model feature importance was assessed through mean Gini decrease across all folds, with the top six features shown for each model (C,D).

### Developmental increase of alpha:theta is globally attenuated in *STXBP1*-RD

Group-wise comparisons of global alpha:theta in *STXBP1*-RD are decreased compared to age-matched neurotypical controls (p<0.0001) and a broad epilepsy (p<0.002) cohort (*Figure 4A,B*) in childhood (3-10 years) and adult/adolescent (10+ years) age bands. Evaluating this continuously, we fit a linear interaction model across all cohorts, selecting the first EEG from each patient/participant (*Figure 4C*) where applicable. While typically developing controls and the broad epilepsy cohort exhibited age-dependent increases in alpha:theta ratios (slopes=0.169 and 0.167 respectively; p=1), *STXBP1*-RD cohorts demonstrated profoundly flattened trajectories (slopes=0.002; Clinical and −0.032; Research). These differences were significant in post-hoc Tukey-adjusted analyses compared to controls (p<0.001) and the broad epilepsy (p<0.05) cohort. Assessing alpha:theta patterns topologically across the scalp, illustrates that this deficit is indeed diffuse and not a product of smoothing over localized dynamics (*Figure 4D*).

**Figure 4.**
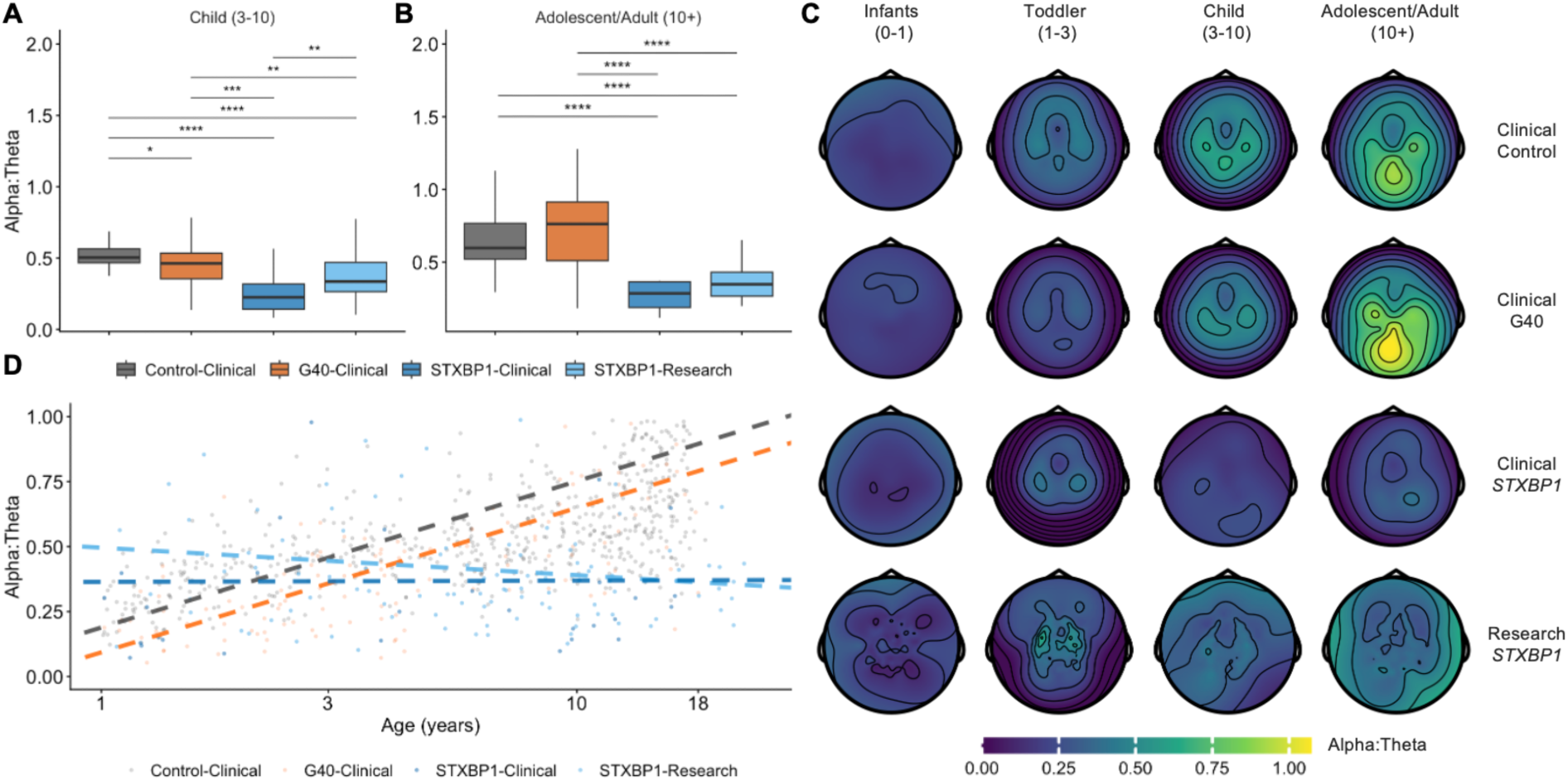
Inter/intra-cohort comparisons of globally assessed alpha:theta. Distribution of global alpha:theta within discrete age-bins: (A) Child (3-10 years) and (B) Adolescent/Adult (>10 years). Significance of comparisons is denoted as: * for p<0.05, ** for p<0.01, *** for p<0.001, **** for p<0.0001. (C) Scatter plot showing individual global alpha:theta as a function of log2-transformed age. Dashed lines represent cohort-specific linear regression fits derived from the interaction model. (D) Median scalp topography of alpha:theta measured across all electrodes assessed by cohort and age band.

### qEEG features replicate across acquisition technologies in *STXBP1*

Our clinical and research *STXBP1*-RD cohorts are potentially confounded by batch-effects due to differences in recording hardware (e.g. 10-20 montage at 256Hz vs 128 channels at 1000Hz), related pre-processing adjustments, and ascertainment bias (i.e. clinical need vs study recruitment). Despite these methodological differences, reductions in alpha:theta relative to typically developing controls were consistently observed across both *STXBP1*-RD cohorts, as demonstrated through age-binned comparisons and linear interaction models (*Figure 4A,B,C*). The convergence of these findings suggests that the reduction of alpha:theta ratios is a robust electrophysiological characteristic of *STXBP1*-RD and is not solely attributable to cohort ascertainment biases.

### Alpha:theta ratios in *STXBP1* correlate with multiple developmental domains

To evaluate how objective electrophysiological metrics relate to real-world developmental status in patients with *STXBP1*-RD, we fit iterative age-adjusted linear regression models to test the associations between spectral features and standardized developmental assessment scores (*Figure 5A*). Significant correlations were detected across multiple functional domains (i.e. gross and fine motor, communication, and cognition), foremost inversely with relative power assessed in the theta powerband and directly in collinear alpha:theta ratios. Across 3/3 gross motor assessments (Bayley-4, GMFM-66, S-CSA) all alpha:theta terms measured globally and regionally (except S-CSA x central-alpha:theta) were correlated with higher functional performance (p<0.04; median normalized estimate = 0.22). Significant positive associations were also observed between global alpha:theta and the Bayley-4 cognitive (p < 0.03; median normalized estimate = 0.28) and fine motor (p<0.02; median normalized estimate = 0.30) scales. While global alpha:theta drives strong associations, regional variations (particularly frontal and occipital) similarly predict functional scores. These findings highlight global and regional alpha:theta power ratios as promising biomarkers of developmental performance across multiple functional domains in *STXBP1*-RD.

**Figure 5.**
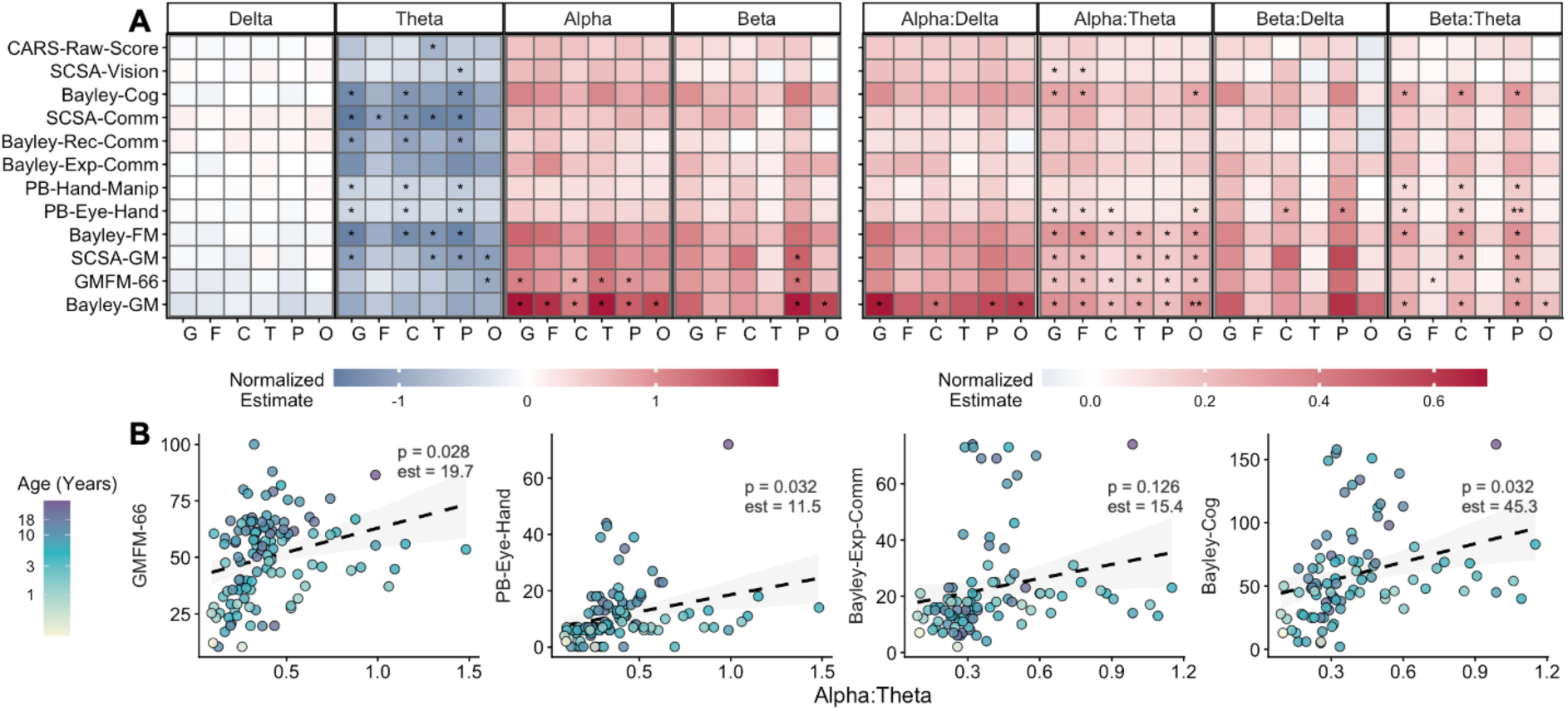
Assessment of correlations among developmental outcomes and spectral features. (A) Heatmap displaying normalized regression estimates (estimate / max assessment score) and statistical significance (* for p<0.05, ** for p<0.01) of spectral feature covariates in age-adjusted linear models predicting assessment scores. To align directional interpretations across assessments, CARS-2 and S-CSA scales were reversed. Feature locality denoted along the lower horizontal axis (G – global, F – frontal, C – central, T – temporal, P – parietal, O – occipital). (B) Scatter plots showing assessment scores against global alpha:theta power ratios; age is denoted by point color.

### Alpha:theta ratios demonstrate moderate-to-good longitudinal stability

To assess the within-participant reliability of spectral features in *STXBP1*-RD over time, we calculated intraclass correlation coefficients (ICC) using all EEGs from participants with repeated recordings collected at an interval of 6-months (n = 74, EEGs = 254, *Figure 6A*). ICCs show a broad distribution (min=0.189, median=0.532, max=0.807) ranging from poor to good with tighter groupings among related features. We find that the lowest performer in this category is the delta powerband (median = 0.325), while the highest across all features are alpha:theta ratios (median = 0.753). This represents a strong methodological endorsement for alpha:theta ratios as a stable assessment of electrophysiological status, even amidst the turbulence of development in *STXBP1*-RD.

**Figure 6.**
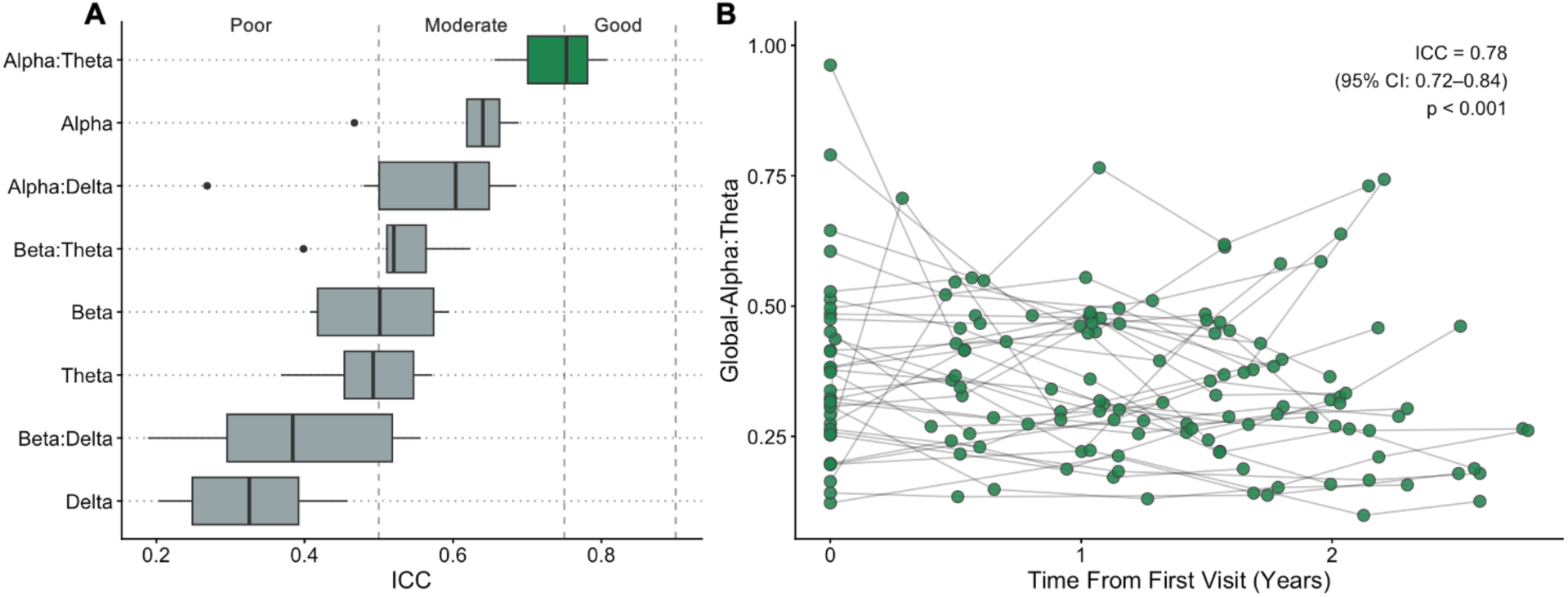
Intraclass correlation analysis of spectral features. (A) Boxplots displaying the distribution of ICCs for global and all regional terms associated with the same root spectral feature (e.g. Alpha includes: global-alpha, frontal-alpha, etc.). (B) Scatter plot of globally assessed alpha:theta with the x-axis denoting time from baseline visit. Connecting lines reflect repeated measures across a single participant.

## Discussion

*STXBP1*-RD is a disorder with complex heterogeneity, for which an adjunct biomarker of clinical outcome could be critical for evaluation of future therapies. Here, we aim to identify quantitative EEG biomarkers of *STXBP1*-RD severity for use in future disease modifying therapy trials. We extend previous work in characterizing the spectral profile of *STXBP1*-RD through the analysis of a combined dataset of retrospective clinical EEGs (33 individuals; 182 recordings) and high-density research recordings (115 individuals; 295 recordings) prospectively collected through the STARR natural history study. Evaluating relative power in canonical frequency bands and their ratios, alpha:theta ratios in *STXBP1*-RD consistently emerged as the most promising candidate biomarker of disease-associated electrophysiological abnormalities and developmental severity. Global and regional measures of alpha:theta demonstrated the strongest discriminative power, distinguishing individuals with *STXBP1*-RD from both typically developing controls and a broad epilepsy cohort. Furthermore, both clinical and research *STXBP1*-RD cohorts exhibited markedly attenuated increases in alpha:theta across developmental age ranges, deviating from developmental EEG patterns seen in both comparator cohorts. Alpha:theta ratios also correlate with outcomes across multiple developmental domains (i.e. gross motor, fine motor, cognition). Lastly, alpha:theta ratios demonstrated the highest longitudinal reliability among spectral features in *STXBP1*-RD. Together, these findings suggest that alpha:theta ratios capture clinically relevant aspects of neurodevelopmental dysfunction in *STXBP1*-RD and support their potential utility as objective biomarkers of developmental severity.

During typical neurodevelopment, the spectral composition of the EEG evolves over time, characterized in part by a relative shift from lower- to higher-frequency activity. Given that reduced alpha:theta ratios reflect relative slowing of the EEG background, the deviations observed in *STXBP1*-RD are not entirely unexpected, as similar spectral abnormalities have been described across other monogenic developmental and epileptic encephalopathies. Increased power in lower-frequency bands has been reported in Angelman syndrome,^36^ Rett syndrome,^22, 23^ and *CDKL5*-RD,^36^ suggesting that EEG slowing likely represents a convergent electrophysiological feature of impaired neurodevelopment across genetically distinct disorders. Our comparisons between *STXBP1*-RD and a broad epilepsy cohort provide further context for this divergence. Despite the presence of epilepsy, individuals in the comparator cohort exhibited age-associated increases in alpha:theta comparable to those observed in typically developing controls. This suggests that the age-related attenuation of alpha:theta in *STXBP1*-RD may reflect underlying neurodevelopmental impairment rather than the presence of epilepsy alone. Notably, this electrophysiological pattern parallels the clinical developmental profile of *STXBP1*-RD, in which early acquisition of developmental skills is frequently followed by a developmental plateau.^14^

Further supporting the relationship between EEG spectral composition and neurodevelopment, previous studies of monogenic developmental and epileptic encephalopathies have demonstrated associations between EEG slowing and performance on standardized developmental assessments. Recent studies in *CDKL5-*RD identified direct relationships between powerband ratios (i.e. alpha:delta, alpha:theta, beta:delta, beta:theta) and assessments of motor and communication domains.^26^ In Angelman Syndrome, delta power was shown to be predictive of cognitive function assessed through the Bayley-4 cognitive sub-domain.^37^ Similarly, in Dup15q syndrome, locally referenced beta power has been shown to correlate with both cognition and clinical severity.^38^ This growing body of work demonstrates that across a spectrum of genetic disorders, qEEG features consistently capture clinically meaningful aspects of neurodevelopmental impairment.

Consistent with these findings, we observed positive associations between alpha:theta ratios and measures of gross motor function, fine motor function, and cognition in *STXBP1*-RD, even after accounting for age. However, these associations were not uniform across developmental domains, with three measures of communication showing no significant correlations with alpha:theta ratios. While this may reflect differences in the neural processes underlying distinct developmental domains, it is also important to consider the sensitivity and reliability of the clinical assessments themselves. Assessments of communication in *STXBP1*-RD, as well as other disorders with severe neurodevelopmental impairment and profound autism, may be especially susceptible to fluctuations in attention, behavioral engagement, and willingness to participate, potentially obscuring relationships between underlying developmental abilities and electrophysiological features. Additionally, given that individuals with *STXBP1*-RD are strongly uniformly delayed in expressive and receptive communication, it is possible that the dynamic range of outcomes measured by developmental testing is not wide enough to stratify severity. Nevertheless, the consistency of associations across multiple independent measures of motor and cognitive function supports the notion that alpha:theta ratios capture a broader dimension of neurodevelopmental severity in *STXBP1*-RD, rather than impairment within a single functional domain.

Although attenuation of alpha:theta ratios in *STXBP1*-RD was observed broadly across the scalp, measures derived from frontal electrodes demonstrated particularly strong discriminatory importance in distinguishing *STXBP1*-RD from comparator cohorts. This raises the question of whether the spatial distribution of spectral abnormalities provides additional insight into the underlying neuropathology of *STXBP1*-RD beyond that captured by global measures of EEG slowing. For example, in our analysis of correlations between developmental outcomes and spectral features, both globally and frontally assessed alpha:theta measures produced robust results, with other regions demonstrating relative reductions in the strength of alpha:theta associations with developmental outcomes. While slowing of the EEG background appears to be a common electrophysiological feature across several monogenic neurodevelopmental disorders, the regional distribution of these abnormalities may differ according to the underlying genetic etiology. In prior work, we demonstrated that random forest models tasked with classifying *SCN1A*-RD, and *SYNGAP1*-RD EEGs from neurotypical controls prioritized alpha:theta ratios measured parietally and occipitally, respectively.^32^ However, it remains unclear whether the discriminatory importance of frontal alpha:theta ratios reflects elevated dysfunction of frontal networks in *STXBP1*-RD. Importantly, others have found evidence that *STXBP1*-RD might have particular dysfunction in the frontal lobe; prior qEEG work has shown prominent slowing particular to the frontal lobes,^20^ and MRI and quantitative MRI-based studies have demonstrated prominent reduced frontal surface area and white matter.^39, 40^ Future work incorporating EEG recordings from multiple monogenic neurodevelopmental disorder cohorts will be valuable in disentangling spectral features that are broadly reflective of developmental impairment from those that are more specific to individual genetic etiologies. Beyond these comparisons, an additional consideration is the extent to which disease-associated spectral abnormalities are conserved in animal models. Previous work in *SYNGAP1*-related disorder, Angelman, and Fragile X has demonstrated that spectral abnormalities observed in mouse models are recapitulated in individuals with the same genetic etiology, providing a precedent for the cross-species translation of qEEG features.^41–43^ Establishing similar electrophysiological signatures in preclinical models of *STXBP1*-RD could provide a valuable framework for evaluating candidate therapeutics using shared quantitative measures across preclinical and clinical studies.

A critical consideration in the selection of outcome measures for clinical trials is their longitudinal reliability, as variability in repeated measures may obscure clinically meaningful changes in response to therapeutic intervention. In individuals with severe neurodevelopmental impairment, performance on standardized developmental assessments may fluctuate as a function of behavioral engagement, attention, and fatigue, independent of underlying developmental abilities. Objective electrophysiological measures may therefore provide a valuable complement to existing clinical outcome measures. Interestingly, we observed substantial variability in longitudinal reliability across spectral features in *STXBP1*-RD, with intraclass correlation coefficients (ICCs) ranging from poor to good (0.19–0.81). While measures of relative delta power demonstrated the lowest agreement (median ICC = 0.33), alpha:theta ratios consistently demonstrated the highest longitudinal reliability (median ICC = 0.75). These findings are consistent with previous work in *CDKL5*-RD, in which alpha:theta ratios similarly demonstrated good agreement across longitudinally collected EEGs. The relatively high longitudinal reliability of alpha:theta ratios raises the possibility that this feature is less susceptible to transient state-related fluctuations, such as changes in arousal, behavioral state, and time of day, and may instead capture more stable aspects of underlying neurodevelopmental dysfunction. Together with its associations with developmental performance, the longitudinal reliability of alpha:theta further supports its potential utility as a complementary outcome measure in clinical trials for *STXBP1*-RD.

These findings should be interpreted within the context of several study limitations. Given the heterogeneity of treatment regimens and the incomplete availability of longitudinal medication histories, we were unable to account for the potential influence of pharmacological interventions on EEG spectral composition. However, prior studies assessing the effects of anti-seizure medications on EEG spectral features, have not demonstrated reliable medication effects, except for benzodiazepines increasing beta activity.^44^ Furthermore, our analyses were restricted to spectral power and powerband ratios, which capture only a subset of the complex dynamics underlying EEG activity. While alpha:theta ratios demonstrated associations across several developmental domains, few associations were observed with measures of expressive communication and autism-related behaviors. Alternative electrophysiological features, such as measures of functional connectivity, may provide complementary insight into these aspects of the clinical phenotype. Additionally, although we demonstrated differences in spectral composition between *STXBP1*-RD and both typically developing and broad epilepsy cohorts, the extent to which these abnormalities are specific to *STXBP1*-RD remains unclear. As discussed above, comparative analyses across monogenic developmental and epileptic encephalopathies will be important in distinguishing electrophysiological features of generalized neurodevelopmental impairment from those associated with individual genetic etiologies. Finally, while we established the longitudinal reliability of alpha:theta ratios, associations between spectral features and developmental performance were evaluated using baseline assessments alone. Consequently, it remains unclear whether within-individual changes in alpha:theta ratios parallel changes in developmental abilities over time. Establishing the sensitivity of these electrophysiological measures to longitudinal developmental gains and therapeutic interventions will be a critical next step in determining their utility as outcome measures in clinical trials.

Collectively, our findings identify the attenuation of age-associated increases in alpha:theta ratios as a prominent electrophysiological characteristic of *STXBP1*-RD. Leveraging complementary retrospective and prospective EEG datasets, we demonstrate that these spectral abnormalities may reflect underlying neurodevelopmental impairment beyond that associated with epilepsy alone. The correlations between alpha:theta ratios and standardized measures of motor and cognitive function, coupled with their relatively high longitudinal reliability, support their potential utility as objective biomarkers of developmental severity. As disease-modifying therapies for *STXBP1*-RD continue to advance, establishing electrophysiological measures that complement existing clinical outcome assessments will be particularly valuable given the heterogeneity of the clinical phenotype. Future work establishing the sensitivity of alpha:theta ratios to developmental gains and therapeutic interventions will be critical to their implementation as outcome measures in clinical trials.

## Acknowledgments

We thank the participants and their family members for taking part in the study.

## Funding

This study was funded by the Center for Epilepsy and NeuroDevelopmental Disorders at Penn/CHOP; the National Institutes of Health National Institute for Neurological Disorders and Stroke (R01 NS127830 and R01 NS131512 to I.H. and K23 NS140491 to J.L.M.); the American Epilepsy Society (AES), Pediatric Epilepsy Research Foundations, and CURE SYNGAP1 through a Research Training Fellowship for Clinicians (J.L.M.); the American Academy of Neurology, AES, Epilepsy Foundation, and American Brain Foundation through the Susan Spencer Award (J.L.M.); the *STXBP1* Foundation through an individual grant (S.M.R.); and the Career Ladder Education Program for Genetic Counselors grant from the Warren Alpert Foundation (S.M.R.).

## Competing interests

H.-T.C.’s spouse has received support from Capsida Biotherapeutics. I.H. has received support from Capsida Biotherapeutics. J.K. serves on the scientific advisory boards of CURE SYNGAP1 and the LGS Foundation and consults for BioMarin. S.D. has consulted for BioMarin, Neurogene, Marinus, Tysha, Ultragenyx, UCB, Capsida, Mahzi Therapeutics, Biogene, Praxis, Neurocrine, AlphaRose, Azafaros, and Lundbeck. He has funding from the NIH, Project 8P, Batten Disease Support and Research Association, and *STXBP1* Foundation. He also serves on advisory boards for the nonprofit foundations SLC6A1Connect, Project 8P, Ring14 USA, FamilieSCN2A, Inchstone, and N of 1 Collaborative. The Precision Medicine Institute at Children’s Hospital Colorado has ongoing partnerships with Illumina. S.M.R. has consulted for Encoded Therapeutics, receives support form the *STXBP1* Foundation, and serves on the scientific advisory board for the *KCNT1* Foundation. J.L.M. serves on the scientific advisory board of CURE SYNGAP1, has received research support from CAMP4 Therapeutics and BioMarin, and consults for CAMP4 Therapeutics. The remaining authors have no conflicts of interest.

## Notes

### Author Declarations

The IRB of the Children's Hospital of Philadelphia gave ethical approval for this work.

## References

1. Saitsu H, Kato M, Mizuguchi T, et al. De novo mutations in the gene encoding STXBP1 (MUNC18-1) cause early infantile epileptic encephalopathy. Nat Genet. Jun 2008;40(6):782–8. doi:10.1038/ng.150

2. Stamberger H, Nikanorova M, Willemsen MH, et al. STXBP1 encephalopathy: A neurodevelopmental disorder including epilepsy. Neurology. Mar 8 2016;86(10):954–62. doi:10.1212/WNL.0000000000002457

3. Xian J, Parthasarathy S, Ruggiero SM, et al. Assessing the landscape of STXBP1-related disorders in 534 individuals. Brain. Jun 3 2022;145(5):1668–1683. doi:10.1093/brain/awab327

4. Lindy AS, Stosser MB, Butler E, et al. Diagnostic outcomes for genetic testing of 70 genes in 8565 patients with epilepsy and neurodevelopmental disorders. Epilepsia. May 2018;59(5):1062–1071. doi:10.1111/epi.14074

5. Ruggiero SM, Xian J, Helbig I. The current landscape of epilepsy genetics: where are we, and where are we going? Curr Opin Neurol. Apr 1 2023;36(2):86–94. doi:10.1097/WCO.0000000000001141

6. Knowles JK, Helbig I, Metcalf CS, et al. Precision medicine for genetic epilepsy on the horizon: Recent advances, present challenges, and suggestions for continued progress. Epilepsia. Oct 2022;63(10):2461–2475. doi:10.1111/epi.17332

7. Loussouarn A, Doummar D, Beaugendre Y, et al. Tremor-like subcortical myoclonus in STXBP1 encephalopathy. Eur J Paediatr Neurol. Sep 2021;34:62–66. doi:10.1016/j.ejpn.2021.06.005

8. Orlando JM, Bane B, Chisari T, et al. Quantification of Neuromotor Control in STXBP1-Related Disorders With Wearable Sensors. Neurol Genet. Dec 2026;12(6):e200439. doi:10.1212/NXG.0000000000200439

9. Thalwitzer KM, Driedger JH, Xian J, et al. Natural History and Developmental Trajectories of Individuals With Disease-Causing Variants in STXBP1. Neurology. Aug 29 2023;101(9):e879–e891. doi:10.1212/WNL.0000000000207550

10. Thalwitzer KM, Xian J, de Campo D, et al. Early life seizures and epileptic spasms in STXBP1-related disorders. Epilepsia. Mar 2024;65(3):805–816. doi:10.1111/epi.17886

11. Goss JR, Prosser B, Helbig I, Son Rigby C. STXBP1: fast-forward to a brighter future - a patient organization perspective. Ther Adv Rare Dis. Jan-Dec 2024;5:26330040241257221. doi:10.1177/26330040241257221

12. Prosser BL, Helbig I. Base editing the synapse: Modeling a complex neurological disorder in non-human primates. Mol Ther. Jun 1 2022;30(6):2114–2116. doi:10.1016/j.ymthe.2022.05.009

13. McKee JL, Ruggiero SM, Cunningham K, et al. A prospective natural history study protocol for clinical trial readiness in synaptic disorders. Epilepsia. Oct 2026;67(10):5448–5463. doi:10.1002/epi.70374

14. Pierce SR, Orlando JM, Ruggiero SM, et al. Feasibility and Validity of Clinical Outcome Measures in a Prospective Natural History Study of *STXBP1*-Related Disorders. medRxiv. 2026:2026.09.15.26361330. doi:10.64898/2026.09.15.26361330

15. Berry-Kravis E, Hessl D, Abbeduto L, et al. Outcome measures for clinical trials in fragile X syndrome. J Dev Behav Pediatr. Sep 2013;34(7):508–22. doi:10.1097/DBP.0b013e31829d1f20

16. Sullivan KR, Ruggiero SM, Xian J, et al. A disease concept model for STXBP1-related disorders. Epilepsia Open. Jun 2023;8(2):320–333. doi:10.1002/epi4.12688

17. Xian J, Thalwitzer KM, McKee J, et al. Delineating clinical and developmental outcomes in STXBP1-related disorders. Brain. Dec 1 2023;146(12):5182–5197. doi:10.1093/brain/awad287

18. Inc. UP. Ultragenyx provides update on the Phase 3 ASPIRE study of GTX-102 in Angelman syndrome. Company press release. Sept 2026;

19. Administration. USFaD. Rare Diseases: Considerations for the Development of Drugs and Biological Products—Guidance for Industry. January 2023;

20. Cossu A, Furia F, Proietti J, et al. Quantitative EEG biomarkers for STXBP1-related disorders. Epilepsia. Dec 2024;65(12):3595–3606. doi:10.1111/epi.18154

21. Billeci L, Sicca F, Maharatna K, et al. On the application of quantitative EEG for characterizing autistic brain: a systematic review. Front Hum Neurosci. 2013;7:442. doi:10.3389/fnhum.2013.00442

22. Saby JN, Mulcahey PJ, Benke TA, et al. Electroencephalographic Correlates of Clinical Severity in the Natural history study of RTT and Related Disorders. Ann Neurol. Jul 2024;96(1):175–186. doi:10.1002/ana.26948

23. Saby JN, Peters SU, Roberts TPL, Nelson CA, Marsh ED. Evoked Potentials and EEG Analysis in Rett Syndrome and Related Developmental Encephalopathies: Towards a Biomarker for Translational Research. Front Integr Neurosci. 2020;14:30. doi:10.3389/fnint.2020.00030

24. Galer PD, McKee JL, Ruggiero SM, et al. Quantitative EEG Spectral Features Differentiate Genetic Epilepsies and Predict Neurologic Outcomes. medRxiv. Oct 10 2024;doi:10.1101/2024.10.09.24315105

25. Martinez LA, Born HA, Harris S, et al. Quantitative EEG Analysis in Angelman Syndrome: Candidate Method for Assessing Therapeutics. Clin EEG Neurosci. Mar 2023;54(2):203–212. doi:10.1177/1550059420973095

26. Saby JN, Fleysh D, Kessler C, et al. Associations between EEG measures and clinical severity in CDKL5 deficiency disorder. Clin Neurophysiol. Nov 2026;191:2112378. doi:10.1016/j.clinph.2026.2112378

27. Bayley N, & Aylward, G. P.. Bayley 4: Scales of Infant and Toddler Development: Technical manual (4th ed.). NCS Pearson, Inc. 2019;

28. Vaughan CATRES, M. E. Van Bourgondien, G. J. Wellman, & S. R. Love Childhood Autism Rating Scale (2nd ed.). Journal of Psychoeducational Assessment. 2010;(29(5), 489–493.)(Western Psychological Services)

29. Abbott M, Jacoby P, Angione K, et al. Psychometric validation of a clinician-reported clinical severity assessment in STXBP1-related disorder. Dev Med Child Neurol. Oct 25 2026;doi:10.1111/dmcn.70570

30. Russell DJ WM, Rosenbaum PL, Avery LM. Gross motor function measure (GMFM-66 & GMFM-88) user’s manual. 2021;3rd ed.MacKeith Press

31. Folio MR, & Fewell, R. R. Peabody Developmental Motor Scales–Third Edition (PDMS-3). PRO-ED. 2023;

32. Galer PD, McKee JL, Ruggiero SM, et al. Quantitative EEG Biomarkers in the Genetic Epilepsies and Associations With Neurologic Outcomes. Neurology. Oct 21 2025;105(8):e214148. doi:10.1212/WNL.0000000000214148

33. Foundation S. STXBP1 voice of the patient report: Patient-focused drug development report. 2024, March 15;

34. Adam Li JF, Anand Prakash Saini, Richard, Höchenberger aMS. MNE-ICALabel: automatically annotating ICA components with ICLabel in Python. J Open Source Software. 2022;7(76):4484

35. McKee JL, Ruggiero SM, Cunningham K, et al. A Prospective Natural History Study Protocol for Clinical Trial Readiness in Synaptic Disorders. medRxiv. Feb 2 2026;doi:10.64898/2026.01.30.26344887

36. Saby JN, Mulcahey PJ, Zavez AE, et al. Electrophysiological biomarkers of brain function in CDKL5 deficiency disorder. Brain Commun. 2022;4(4):fcac197. doi:10.1093/braincomms/fcac197

37. Ostrowski LM, Spencer ER, Bird LM, et al. Delta power robustly predicts cognitive function in Angelman syndrome. Ann Clin Transl Neurol. Jul 2021;8(7):1433–1445. doi:10.1002/acn3.51385

38. Hipp JF, Chamberlain S, DiStefano C, et al. Excess EEG beta-band oscillations in Dup15q syndrome correlate with clinical severity. Transl Psychiatry. Jun 15 2026;16(1)doi:10.1038/s41398-026-04171-7

39. Lenge M, Dainelli A, Balestrini S, et al. Associations of Cortical and Subcortical White Matter Morphometric Abnormalities With Clinical and Genetic Findings in STXBP1 Encephalopathy. Neurol Genet. Oct 2026;12(5):e200416. doi:10.1212/NXG.0000000000200416

40. Barcia G, Chemaly N, Gobin S, et al. Early epileptic encephalopathies associated with STXBP1 mutations: Could we better delineate the phenotype? Eur J Med Genet. Jan 2014;57(1):15–20. doi:10.1016/j.ejmg.2013.10.006

41. Felix AJ, Brown BL, Marotta N, et al. Translatable electrophysiological and behavioral abnormalities in a humanized model of SYNGAP1-disorder. Mol Psychiatry. Nov 2026;31(11):6293–6307. doi:10.1038/s41380-026-03698-x

42. Lovelace JW, Ethell IM, Binder DK, Razak KA. Translation-relevant EEG phenotypes in a mouse model of Fragile X Syndrome. Neurobiol Dis. Jul 2018;115:39–48. doi:10.1016/j.nbd.2018.03.012

43. Sidorov MS, Deck GM, Dolatshahi M, et al. Delta rhythmicity is a reliable EEG biomarker in Angelman syndrome: a parallel mouse and human analysis. J Neurodev Disord. 2017;9:17. doi:10.1186/s11689-017-9195-8

44. Holler Y, Helmstaedter C, Lehnertz K. Quantitative Pharmaco-Electroencephalography in Antiepileptic Drug Research. CNS Drugs. Sep 2018;32(9):839–848. doi:10.1007/s40263-018-0557-x

